# An Automated Algorithm for Improving the Accuracy of CT-Based Deep Learning Acetabular Segmentations Generated by TotalSegmentator v2

**DOI:** 10.64898/2026.12.08.26369611

**Authors:** Siqi Zhang, Rakesh Mohankumar, Ali Naraghi, Cari Whyne, Adele Changoor, Andy K.O. Wong

**Affiliations:** Rehabilitation Sciences Institute, Temerty Faculty of Medicine, University of Toronto, Toronto, ON, Canada; Schroeder Arthritis Institute, University Health Network, Toronto, ON, Canada; Joint Department of Medical Imaging, University Health Network, Toronto, ON, Canada; Sunnybrook Research Institute, Toronto, ON, Canada; Institute of Biomedical Engineering, University of Toronto, Toronto, ON, Canada; Lunenfeld Tanenbaum Research Institute, Sinai Health System, Toronto, ON, Canada; Department of Surgery and Department of Laboratory Medicine and Pathobiology, Temerty Faculty of Medicine, University of Toronto, Toronto, ON, Canada; University Health Network Research Institute, Toronto, ON, Canada; Division of Epidemiology, Dalla Lana School of Public Health, University of Toronto, Toronto, ON, Canada

**Keywords:** Image segmentation, hip bone, acetabulum, computed tomography, post-processing

## Abstract

**Background:** Accurate acetabular segmentation is important for quantitative evaluation of hip morphology and joint structure. TotalSegmentator v2 enables scalable automated segmentation of the hip bone from computed tomography images, but focal segmentation errors may persist in the anatomically complex acetabular region despite strong overall performance. This study aimed to develop and externally validate an automated algorithm for refining CT-based acetabular segmentations generated by TotalSegmentator v2.

**Methods:** A heuristic post-processing algorithm was developed to refine hip bone segmentations generated by TotalSegmentator v2 within an anatomically defined acetabular region using intensity-based processing, morphological operations, and rule-based slice-wise correction. A subset of the TotalSegmentator dataset (N=104) was used for algorithm development, and CT datasets derived from publicly available repositories [KiTS19 (N=54) and MSD_T10 (N=308)] were used for external validation. Original and refined segmentations were compared against reference segmentations to gauge accuracy within the acetabular region using Dice similarity coefficient (DSC), surface DSC with a 3-mm tolerance, average surface distance (ASD), and Hausdorff distance at the 95th and 100th percentiles (HD95 and HD100). Within each dataset, one-sided paired t-tests were used to assess improvement in segmentation accuracy after post-processing.

**Results:** Across the development and validation datasets, post-processing significantly improved DSC, surface DSC, ASD, and HD95 for both hips (all P<0.001). In the external validation datasets, DSC increased by 0.011–0.019 and surface DSC by 0.011–0.017, while ASD decreased by 22.9%–34.7% and HD95 by 21.6%–37.1%. Improvements in HD100 were less consistent across datasets and sides.

**Conclusions:** In two external CT datasets, post-processing improved volumetric overlap and surface agreement with reference annotations for acetabular segmentations generated by TotalSegmentator v2.

## Introduction

Accurate acetabular segmentation is important for clinical evaluation of hip morphology and surgical planning. In particular, delineation of the acetabular rim enables assessment of femoral head coverage and acetabular orientation, whereas distinction between the lunate surface and the acetabular fossa is necessary for joint space measurement and evaluation of hip joint biomechanics (1–3). CT plays a central role for three-dimensional osseous assessment of the hip. Thus, automated CT-based acetabular segmentation is essential for scalable and reproducible quantitative evaluation of hip morphology and joint structure.

Deep learning-based approaches represent the current state of the art in medical image segmentation (4). Among currently available tools, TotalSegmentator, a nnU-Net-based framework for CT and MR segmentation, has emerged as one of the most widely used solutions (5,6). Its open-source design, ready-to-use implementation, and robustness across heterogeneous scan settings make it well suited for broad use in clinical imaging research. For CT-based hip bone segmentation, TotalSegmentator has demonstrated performance superior to other whole-body segmentation models and comparable to that of models developed specifically for hip joint segmentation (7–10).

Despite strong overall performance metrics, visual inspection of the TotalSegmentator v2 outputs revealed clinically relevant errors in the acetabular region, including over-segmentation within the acetabular fossa, under-segmentation of the acetabular rim, and inadequate recognition of anatomic variant structures such as the supraacetabular fossa and superior acetabular roof notch (11,12). Similar errors were also observed in the ground-truth annotations of the TotalSegmentator dataset, suggesting that reported performance may be overly optimistic (13). This likely reflects both the limited sensitivity of global (as opposed to regional) congruency metrics to errors in anatomically complex subregions such as the acetabulum and their dependence on ground-truth quality (8,14). Accurate evaluation therefore requires verification and, where necessary, correction of ground-truth annotations. These limitations provide the rationale for a targeted post-processing algorithm to improve acetabular segmentations derived from TotalSegmentator outputs in a manner consistent with its open-source design.

The primary objective of the present study was therefore to develop and validate an automated post-processing algorithm to refine deep learning-based (TotalSegmentator) acetabular segmentations from CT images. We hypothesized that the post-processing algorithm would enhance the anatomical accuracy of acetabular segmentations generated by TotalSegmentator v2, as demonstrated by improved overlap and surface-based congruency with reference segmentations.

## Methods

### Datasets

A pre-existing subset of the TotalSegmentator dataset, comprising 203 hips from 102 CT scans, was used for algorithm development. The TotalSegmentator subset includes heterogeneous CT scans sampled from a range of clinical examinations (5,15). For external validation, two independent CT sub-datasets curated by the CTPelvic1K initiative were used (10). The KiTS19 dataset includes 88 hips from 44 arterial phase abdominal CT scans of patients with kidney cancer (16). The MSD_T10 dataset includes 310 hips from 155 portal venous phase abdominal CT scans in patients with colon cancer (17). Contrast enhancement was expected to have minimal impact on acetabular segmentation because major contrast-opacified vessels are not in proximity to the acetabular region of interest. All images were publicly available in de-identified NIfTI format. Ethical review was deemed exempt by the University of Toronto Research Ethics Board in accordance with Tri-Council Policy Statement 2, Article 2.2, as this study involved only secondary analysis of openly available datasets containing no identifiable information (18).

For algorithm development, ground truth annotations of the hip bones from the TotalSegmentator subset were manually corrected to generate more accurate reference segmentations (15). Corrections were performed within 3D Slicer by a sports medicine surgeon with 3 years of experience (S.Z.), after which they were reviewed and approved by two senior musculoskeletal radiologists, each with over 10 years of experience (R.M., A.N.) (19). In accordance with recommendations for open and reproducible musculoskeletal analysis guidelines, the corrected hip bone annotations have been made openly available through Zenodo (https://zenodo.org/records/18853791) (20,21). For the external validation datasets, S.Z. visually inspected the pelvis annotations created by the CTPelvic1K initiative specifically within the acetabular region of interest (22). The acetabular annotations were considered sufficiently accurate and required no further revision for use in this study.

Hips from the image datasets above were excluded if the acetabulum was incompletely captured within the field of view, or if an ipsilateral metal hip implant, focal acetabular lesion, or pelvic fracture were present. After exclusions, the development dataset included 104 hips, and the KiTS19 and MSD_T10 validation datasets included 54 and 308 hips, respectively (Figure 1).

**Figure 1.**
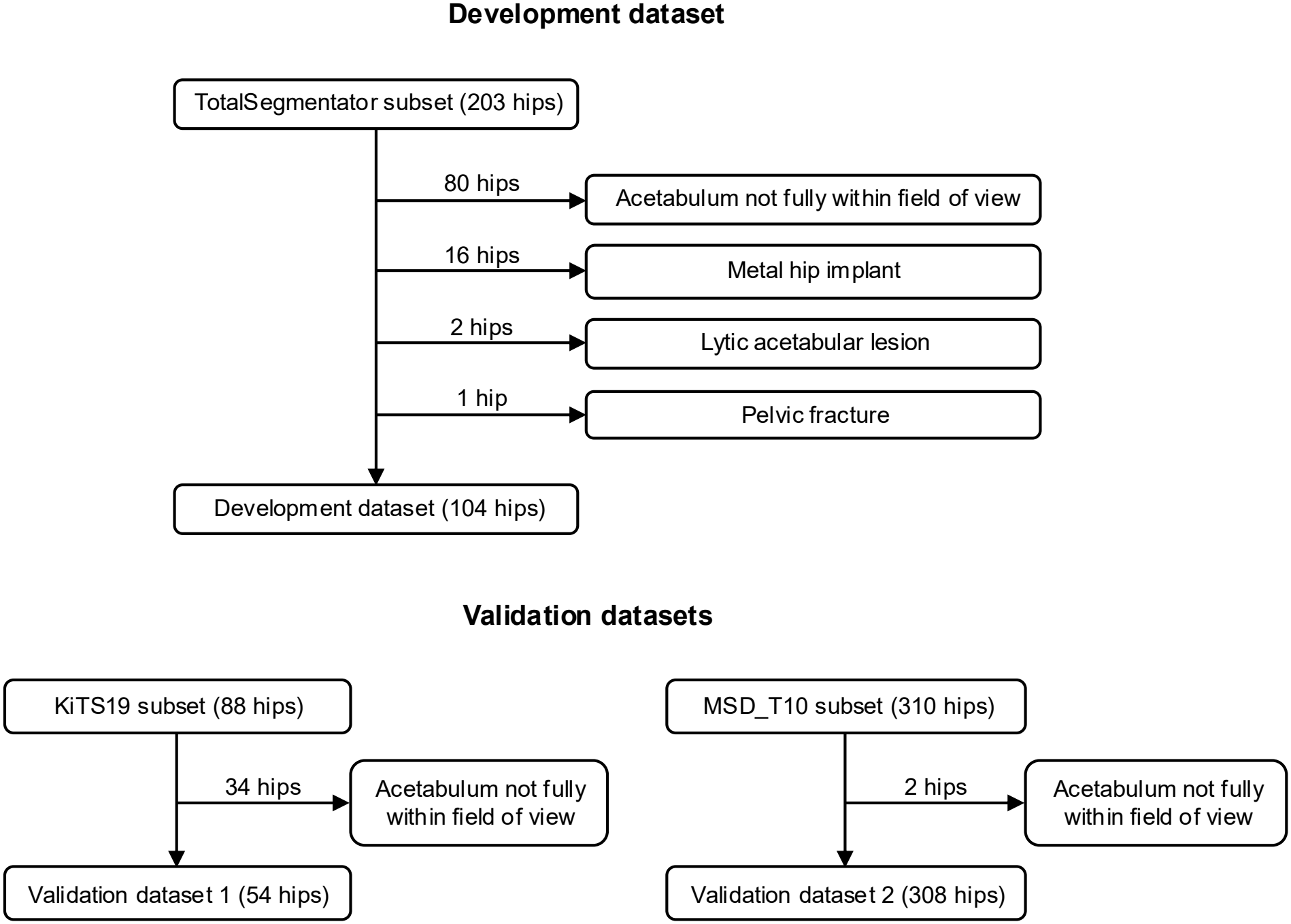
Flowchart of inclusion and exclusion for the development and validation datasets.

### Segmentation and post-processing algorithm

All CT images underwent a standardized workflow in which hip bone segmentations were generated using TotalSegmentator v2 and then selectively refined within the acetabular region using intensity-based processing, morphological operations, and rule-based slice-wise correction (Figure 2). The CT image and original TotalSegmentator-derived hip bone segmentation were resampled to a 1.5-mm isotropic processing grid, using linear interpolation for the CT image and nearest-neighbor interpolation for the segmentation, to ensure consistent slice spacing and voxel dimensions for subsequent slice-indexed landmark identification and voxel count-based post-processing operations applied on images acquired at different settings.

**Figure 2.**
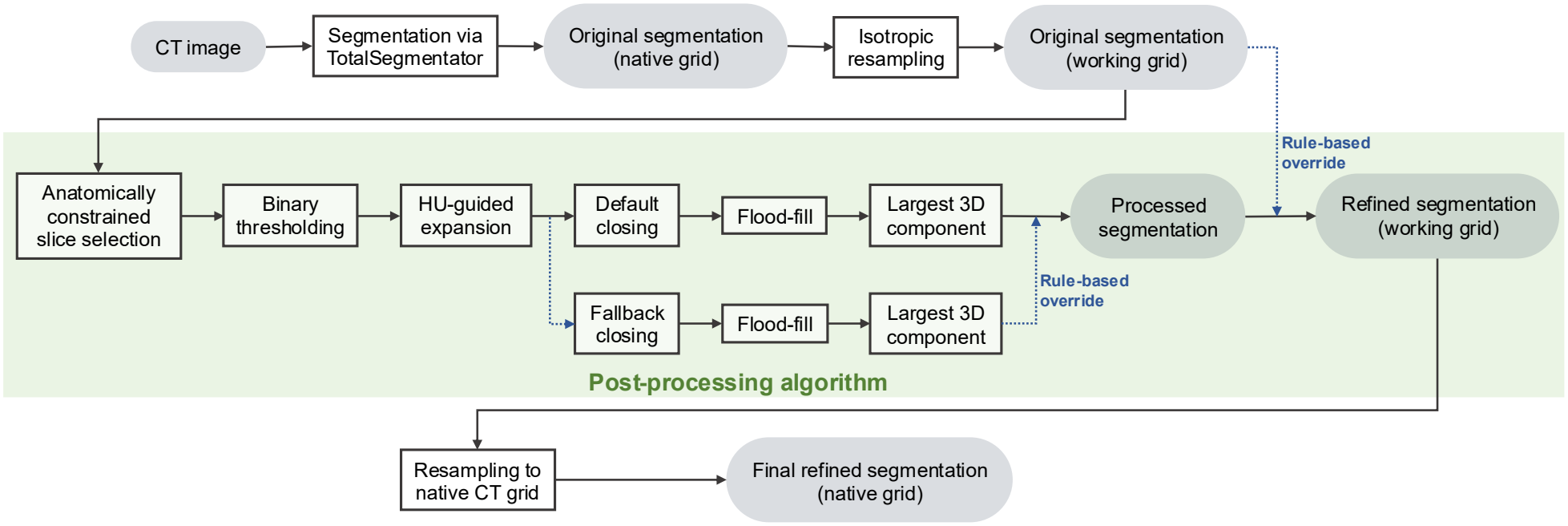
Segmentation and post-processing algorithm.

The inferior and superior boundaries of the acetabulum were determined from features of the resampled hip bone segmentations. Slices containing the obturator foramen were identified based on the longest contiguous run of axial slices containing more than one connected component within the hip bone segmentations. The *inferior acetabular boundary* was defined as 6 mm inferior to the superior margin of the obturator foramen. The slice corresponding to the acetabular roof was identified as the first slice iterated superiorly beginning from the inferior acetabular boundary, in which the bone segmentation exhibited solidity (a fully enclosed object without focal concavities, mathematically defined by the ratio of the object’s area to the area of its convex hull) >0.9 (23). This threshold was selected based on solidity values that corresponded to the progression of the joint space void on successive slices (Figure 3). The *superior acetabular boundary* was defined as 9 mm superior to the acetabular roof. All subsequent image processing was restricted to this anatomically defined acetabular slab of CT slices.

**Figure 3.**
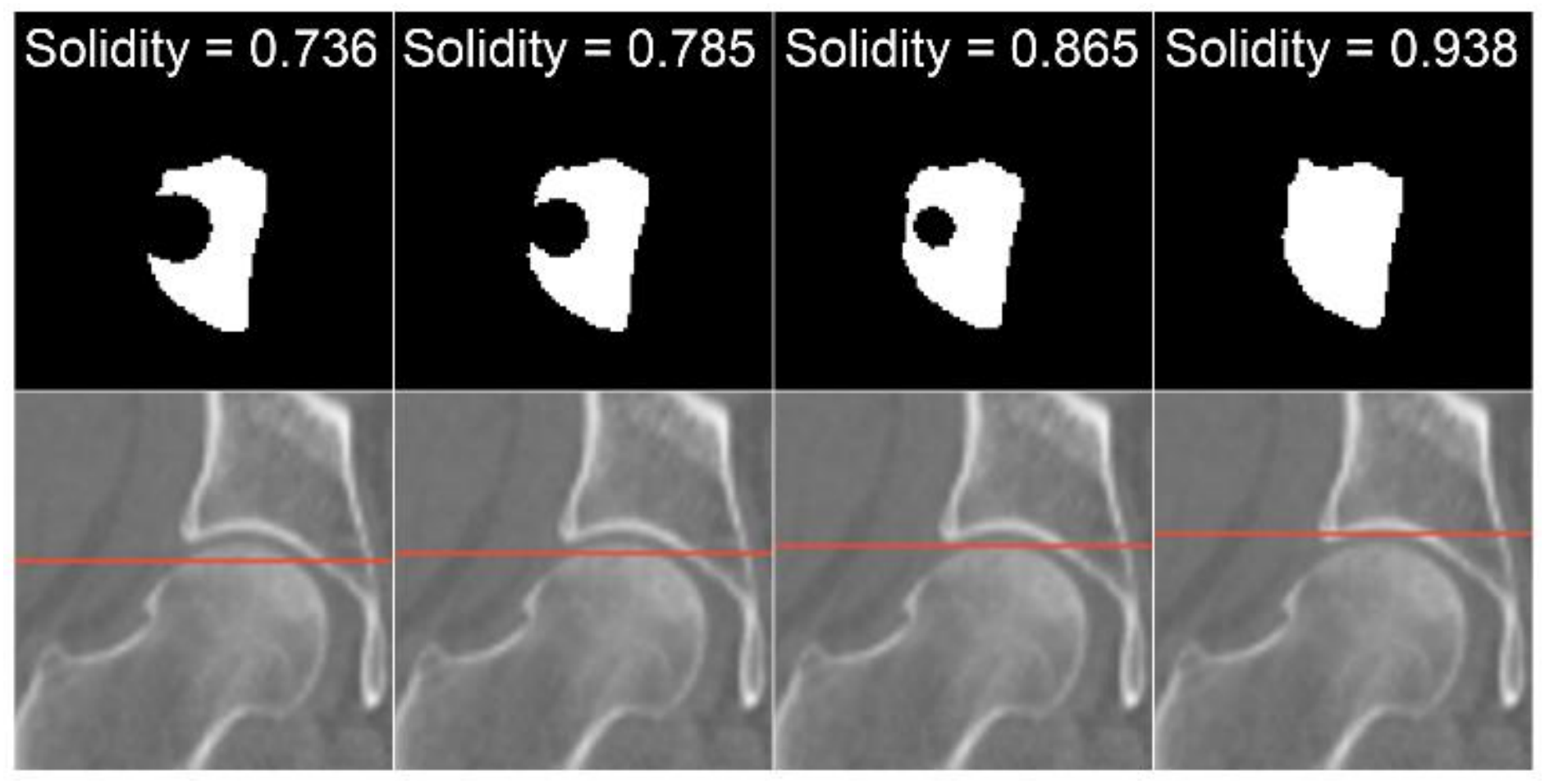
Representative axial slices from the original TotalSegmentator hip bone segmentation showing progressive enclosure of the joint space void by the acetabular roof across successive slices. Solidity increased with progressive closure of the bony contour and was greater than 0.9 in slices where the void was fully enclosed, whereas all other slices remained below this threshold.

Binary intensity thresholding was applied to this CT volume using a lower cutoff of 150 Hounsfield Units (HU) to suppress non-osseous voxels that were over-segmented in the original mask. HU-guided mask expansion was then performed by adding all voxels with attenuation values greater than 300 HU that were connected to the thresholded mask, thereby restoring under-segmented portions of the acetabular rim. To prevent erroneous incorporation of adjacent femoral head voxels in slices with minimal joint space, expansion was suppressed on any slice where it would have added more than 40 voxels. The resulting mask underwent morphological closing with a 3 × 3 diamond-shaped structuring element, followed by flood-filling and selection of the largest 3D connected component.

To address larger gaps in the acetabular bony contour that were not closed by the 3 × 3 kernel, morphological closing was also performed using a 7 × 7 diamond-shaped structuring element as a fallback strategy. This was followed by the same flood-filling and 3D connected-component pruning steps. Slice-wise voxel count differences between the default and fallback segmentations were computed, and slices where the difference exceeded 60 voxels (fallback − default) were replaced with the fallback result. This strategy allowed more aggressive morphological closing to be applied selectively in slices where the bony contour failed to close with the smaller kernel, while preserving the smaller kernel for most slices to reduce undesired closure of the acetabular fossa. Finally, to identify slices in which processing had resulted in degradation rather than improvement, slice-wise voxel count differences between the processed and original segmentations were computed. Slices where the difference was less than −10 or greater than 200 voxels (original − processed) were replaced with the original segmentation to generate the refined segmentation. Differences below −10 were expected to indicate excess voxel inclusion, consistent with undesired closure of enclosed joint space near the acetabular roof, whereas differences above 200 were expected to indicate substantial voxel loss due to failed contour closure. The voxel-difference distributions from the development dataset used to inform these empirical thresholds are shown in Figure S1. After post-processing, the refined segmentation was resampled back to the native CT grid using nearest-neighbor interpolation for final output. All slice-wise voxel-difference cutoffs were predefined empirically during algorithm development using only the development dataset and were selected based on visual inspection of intermediate segmentation outputs. The algorithm implementation is publicly available at https://github.com/DrAKLabs/acetabular-segmentation-postprocessing.

### Algorithm validation and statistical analysis

Acetabular segmentation accuracy was evaluated within the predefined acetabular region of interest targeted by the post-processing algorithm. For both the original TotalSegmentator output and the refined segmentation, accuracy was assessed against reference segmentations in the native CT grid using the Dice similarity coefficient (DSC) as a volumetric overlap metric, and surface-based metrics including surface DSC (3-mm tolerance), average surface distance (ASD), and Hausdorff distance (HD; 95th and 100th percentiles) (24–26). The same statistics were derived for both development and validation datasets. Within each dataset, one-sided paired t-tests were used to compare each metric between the original TotalSegmentator output and the refined segmentation to determine whether the post-processing algorithm improved acetabular segmentation performance. Statistical significance was set at an α level of 0.05. Sample-size requirements for the external validation datasets were estimated based on the ability to detect a 15% relative reduction in ASD with 80% power using a one-sided paired t-test. The minimum required sample sizes were 14 left hips and 18 right hips, based on the mean original ASD values and standard deviations of paired ASD differences computed from the development dataset.

## Results

### Dataset characteristics

The TotalSegmentator subset used for algorithm development included predominantly older male patients, with a mean age of 67.3±11.9 years and CT scans acquired with isotropic 1.5-mm voxel spacing. The KiTS19 external validation subset included more female than male patients, with a mean age of 61.7±11.4 years, mean in-plane voxel spacing of 0.83±0.10 mm, and mean slice thickness of 1.65±0.91 mm. The 27 CT scans represented 26 distinct voxel-spacing configurations. In the MSD_T10 external validation subset, the mean in-plane voxel spacing was 0.76±0.11 mm and the mean slice thickness was 4.53±0.93 mm. The 154 CT scans represented 111 distinct voxel-spacing configurations. Age and sex were not available for this dataset (Table 1).

**Table 1.**
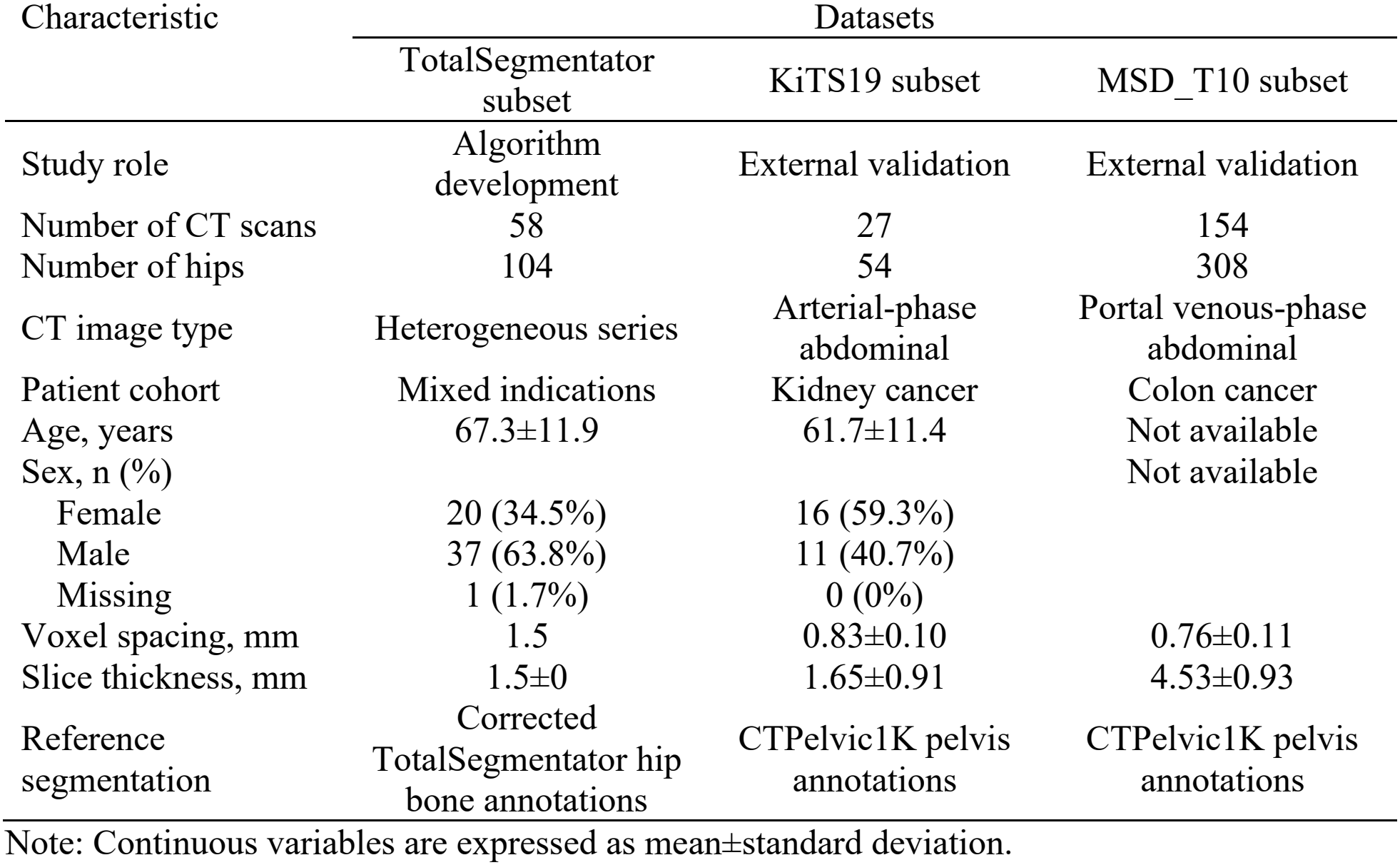
Dataset characteristics for development and external validation datasets.

| Characteristic | Datasets |  |  |
|  | TotalSegmentator subset | KiTS19 subset | MSD_T10 subset |
|---|---|---|---|
| Study role | Algorithm development | External validation | External validation |
| Number of CT scans | 58 | 27 | 154 |
| Number of hips | 104 | 54 | 308 |
| CT image type | Heterogeneous series | Arterial-phase abdominal | Portal venous-phase abdominal |
| Patient cohort | Mixed indications | Kidney cancer | Colon cancer |
| Age, years | 67.3±11.9 | 61.7±11.4 | Not available |
| Sex, n (%) |  |  | Not available |
| Female | 20 (34.5%) | 16 (59.3%) |  |
| Male | 37 (63.8%) | 11 (40.7%) |  |
| Missing | 1 (1.7%) | 0 (0%) |  |
| Voxel spacing, mm | 1.5 | 0.83±0.10 | 0.76±0.11 |
| Slice thickness, mm | 1.5±0 | 1.65±0.91 | 4.53±0.93 |
| Reference segmentation | Corrected TotalSegmentator hip bone annotations | CTPelvic1K pelvis annotations | CTPelvic1K pelvis annotations |

Note: Continuous variables are expressed as mean±standard deviation.

### Segmentation accuracy

The refined segmentations showed higher DSC values than the original TotalSegmentator v2 output for both left and right hips in each dataset. Surface-based metrics also improved after post-processing, with higher surface DSC values and lower ASD and HD95 values in each dataset and on both sides. HD100 showed less consistent improvement in the external validation datasets, decreasing for the right hip in KiTS19 and for both sides in MSD_T10; though it did not significantly differ between the original and refined segmentations for either side in the development dataset in the first place (Table 2).

**Table 2.** Accuracy of acetabular segmentations before and after post-processing across datasets.

| Metric | Side | Dataset | Original segmentation | Refined segmentation | Difference | P value |
|---|---|---|---|---|---|---|
| DSC | Left | Development (TotalSegmentator) | 0.960±0.007 | 0.964±0.007 | 0.003 | <0.001* |
|  |  | Validation (KiTS19) | 0.928±0.010 | 0.943±0.009 | 0.015 | <0.001* |
|  |  | Validation (MSD_T10) | 0.926±0.011 | 0.937±0.012 | 0.011 | <0.001* |
|  | Right | Development (TotalSegmentator) | 0.959±0.006 | 0.967±0.007 | 0.007 | <0.001* |
|  |  | Validation (KiTS19) | 0.926±0.011 | 0.945±0.010 | 0.019 | <0.001* |
|  |  | Validation (MSD_T10) | 0.925±0.011 | 0.939±0.011 | 0.014 | <0.001* |
| Surface DSC | Left | Development (TotalSegmentator) | 0.986±0.007 | 0.995±0.005 | 0.009 | <0.001* |
|  |  | Validation (KiTS19) | 0.981±0.008 | 0.992±0.008 | 0.011 | <0.001* |
|  |  | Validation (MSD_T10) | 0.967±0.013 | 0.979±0.013 | 0.012 | <0.001* |
|  | Right | Development (TotalSegmentator) | 0.981±0.008 | 0.994±0.008 | 0.013 | <0.001* |
|  |  | Validation (KiTS19) | 0.978±0.009 | 0.994±0.006 | 0.016 | <0.001* |
|  |  | Validation (MSD_T10) | 0.963±0.014 | 0.980±0.013 | 0.017 | <0.001* |
| ASD (mm) | Left | Development (TotalSegmentator) | 0.268±0.046 | 0.204±0.044 | -0.065 (-24.1%) | <0.001* |
|  |  | Validation (KiTS19) | 0.495±0.086 | 0.358±0.062 | -0.137 (-27.7%) | <0.001* |
|  |  | Validation (MSD_T10) | 0.422±0.076 | 0.326±0.073 | -0.097 (-22.9%) | <0.001* |
|  | Right | Development (TotalSegmentator) | 0.290±0.056 | 0.197±0.063 | -0.093 (-32.0%) | <0.001* |
|  |  | Validation (KiTS19) | 0.499±0.093 | 0.326±0.070 | -0.173 (-34.7%) | <0.001* |
|  |  | Validation (MSD_T10) | 0.438±0.078 | 0.314±0.076 | -0.125 (-28.4%) | <0.001* |
| HD95 (mm) | Left | Development (TotalSegmentator) | 1.837±0.391 | 1.556±0.206 | -0.281 (-15.3%) | <0.001* |
|  |  | Validation (KiTS19) | 2.265±0.293 | 1.775±0.470 | -0.489 (-21.6%) | <0.001* |
|  |  | Validation (MSD_T10) | 2.609±0.710 | 1.834±0.666 | -0.775 (-29.7%) | <0.001* |
|  | Right | Development (TotalSegmentator) | 2.006±0.464 | 1.572±0.366 | -0.434 (-21.6%) | <0.001* |
|  |  | Validation (KiTS19) | 2.313±0.343 | 1.531±0.315 | -0.782 (-33.8%) | <0.001* |
|  |  | Validation (MSD_T10) | 2.736±0.699 | 1.721±0.596 | -1.015 (-37.1%) | <0.001* |
| HD100 (mm) | Left | Development (TotalSegmentator) | 6.369±1.072 | 6.834±3.227 | 0.466 (7.3%) | 0.156 |
|  |  | Validation (KiTS19) | 6.923±1.105 | 6.655±2.249 | -0.268 (-3.9%) | 0.262 |
|  |  | Validation (MSD_T10) | 7.260±1.788 | 6.704±2.114 | -0.555 (-7.6%) | <0.001* |
|  | Right | Development (TotalSegmentator) | 8.420±6.438 | 8.181±6.835 | -0.240 (-2.8%) | 0.257 |
|  |  | Validation (KiTS19) | 7.549±1.630 | 6.421±2.302 | -1.13 (-14.9%) | 0.005* |
|  |  | Validation (MSD_T10) | 8.034±3.071 | 7.003±3.685 | -1.031 (-12.8%) | <0.001* |

Note: Original and refined segmentation metric values are presented as mean±standard deviation. Differences represent refined minus original mean metric values, with percentage changes relative to the original values shown in parentheses for ASD, HD95, and HD100. DSC, Dice similarity coefficient; ASD, average surface distance; HD95, 95th-percentile Hausdorff distance; HD100, 100th-percentile Hausdorff distance. \*=Statistical significance at α=0.05.

Visual assessment demonstrated that the improvements commonly involved recovery of under-segmented acetabular rim voxels and removal of incorrectly included non-osseous voxels within the joint space. Representative visual examples of acetabular segmentations before and after post-processing refinement are shown in Figure 4. Residual errors were observed when neither closing operation adequately closed a gap in the bony contour and the resulting voxel loss remained below the rule-based rejection threshold. Representative processing pathways of the refinement algorithm are shown in Figure 5.

**Figure 4.**
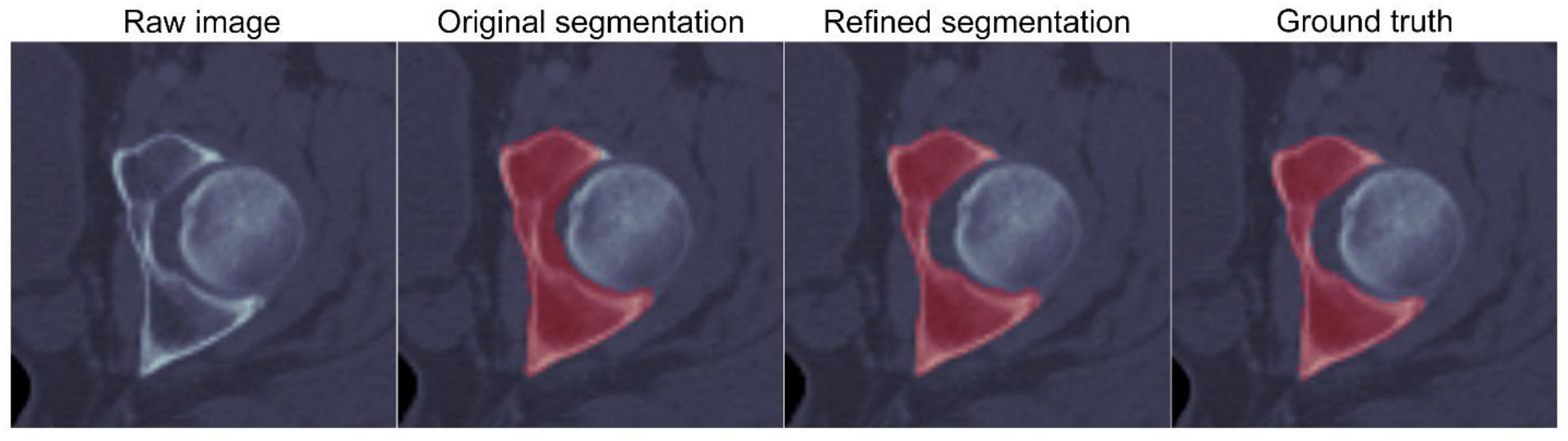
Representative acetabular segmentation before and after post-processing refinement. Post-processing improved agreement with ground truth by recovering acetabular rim voxels and suppressing incorrectly included non-osseous voxels within the acetabular fossa.

**Figure 5.**
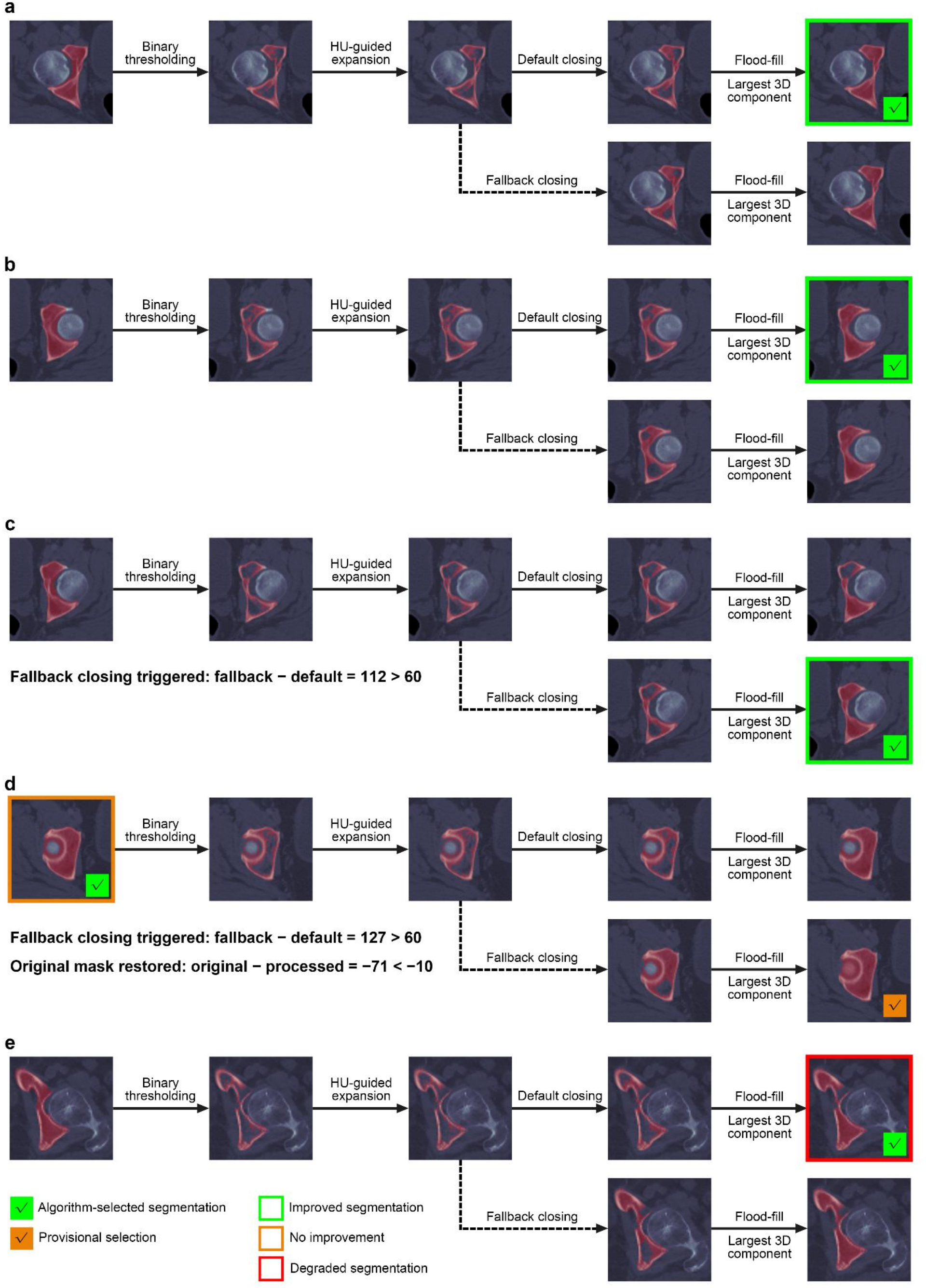
Representative processing pathways of the acetabular segmentation refinement algorithm. All examples are from the development dataset. (a) Default refinement pathway with removal of soft-tissue voxels within the acetabular fossa. (b) Default refinement pathway with removal of soft-tissue voxels from the acetabular fossa and restoration of missing acetabular voxels. (c) Fallback closing pathway selected after default morphological closing failed to close a discontinuity in the acetabular bony contour. (d) Fallback closing was provisionally selected but subsequently rejected after degradation was detected, resulting in retention of the original segmentation. (e) Example of a residual error in which the refinement output degraded the original segmentation and was not rejected by the algorithm.

## Discussion

This study presented a heuristic post-processing algorithm for refining CT-based TotalSegmentator-generated acetabular segmentations developed using a subset of the TotalSegmentator dataset and validated against reference segmentations from two publicly available CT imaging subsets. The algorithm significantly improved acetabular segmentation accuracy in both the development and independent external validation datasets. In the validation datasets, DSC increased by 0.011–0.019, surface DSC at a 3-mm tolerance increased by 0.011–0.017, ASD decreased by 22.9%–34.7%, and HD95 decreased by 21.6%–37.1%. HD100 showed a less consistent pattern of improvement. The consistent improvements in DSC indicate greater volumetric overlap with the reference segmentations, while improvements in surface DSC, ASD, and HD95 demonstrate better overall boundary agreement after post-processing. In contrast, HD100, which reflects the maximum surface discrepancy between segmentations, showed less consistent improvement. This likely reflects the sensitivity of HD100 to isolated local boundary errors that may remain even when the overall segmentation is improved. Thus, the algorithm improved both volumetric and surface-based accuracy but did not consistently eliminate the most extreme residual boundary discrepancies.

The two external validation datasets showed broadly similar baseline segmentation accuracy (mean DSC range, 0.925–0.928) and comparable improvements after post-processing (mean DSC increase, 0.011–0.019). In contrast, baseline acetabular segmentation accuracy was higher in the development subset (mean DSC range, 0.959–0.960). This may be explained in part by the fact that all but two images in the development subset had been included in the training data used to develop the original TotalSegmentator model. In addition, the development images had a native isotropic voxel spacing of 1.5 mm, matching the input resolution of the high-resolution TotalSegmentator model, whereas the external validation datasets included images with greater and more variable native through-plane spacing. Although all images were resampled to 1.5-mm isotropic spacing before segmentation, resampling could not restore spatial detail absent from the original images. These differences may therefore have affected both the initial segmentation accuracy and the magnitude of improvement achieved through post-processing.

Although this study did not directly evaluate whether segmentation refinement improved downstream clinical measurements, the observed corrections occurred within regions relevant to hip morphology and joint space assessment. On visual inspection, the most apparent improvement was the removal of non-osseous voxels within the acetabular fossa, improving delineation of the boundary between the acetabular fossa and the lunate surface. The method also reduced over-segmentation along the lunate surface, which may affect automated quantification of hip joint space width in patients with degenerative hip conditions (27). Re-inclusion of osseous voxels along the acetabular rim may also support more accurate assessment of femoral head coverage and acetabular morphology, which are relevant to the evaluation of pincer morphology, hip dysplasia, and acetabular version abnormalities (3).

This study has several limitations. First, the proposed method is a heuristic, rule-based post-processing algorithm. As a result, its decision rules and thresholds may not fully address the range of segmentation errors encountered across different imaging settings and pathologies. These thresholds were defined empirically during algorithm development based on anatomical considerations, expected CT attenuation patterns, and visual inspection of intermediate segmentation outputs. No formal optimization strategy was developed to further refine these parameters. The post-processing rules were developed and evaluated using outputs from TotalSegmentator v2, an earlier release of the model. The observed improvements therefore apply to the v2 outputs evaluated in this study. Second, the generalizability of the algorithm to highly complex hip pathology remains uncertain. Hips with focal acetabular lesions, pelvic fractures, or ipsilateral hip metal implants were excluded from this study because these conditions can substantially alter local osseous anatomy. In these cases, the original TotalSegmentator output was often substantially compromised, limiting their suitability for targeted post-processing refinement. However, the algorithm was evaluated across three datasets with heterogeneous CT acquisition characteristics and voxel spacing, and the consistent improvements observed across the development and external validation datasets support its generalizability across a range of routine CT scanning settings. Third, the post-processing algorithm was limited to the predefined acetabular slab rather than the entire hip bone. Residual TotalSegmentator errors outside the acetabular slab were therefore not addressed. Finally, although post-processing modified the acetabular segmentation boundaries in anatomically relevant regions, this study did not assess whether the refined segmentations translated into more accurate task-specific measurements of joint space width or hip morphology.

## Conclusions

In two external CT datasets, post-processing improved volumetric overlap and surface agreement with reference annotations for acetabular segmentations generated by TotalSegmentator v2.

## Data Availability

All data produced are available online at https://doi.org/10.5281/zenodo.18853791.

https://zenodo.org/records/10047263

https://drive.google.com/file/d/1m7tMpE9qEcQGQjL_BdMD-Mvgmc44hG1Y/view

https://github.com/neheller/kits19

https://zenodo.org/records/4588403

https://doi.org/10.5281/zenodo.18853791

## Author Contributions

(I) Conception and design: S Zhang, C Whyne, A Changoor, AKO Wong; (II) Administrative support: AKO Wong; (III) Provision of study materials or patients: AKO Wong; (IV) Collection and assembly of data: S Zhang, R Mohankumar, A Naraghi, AKO Wong; (V) Data analysis and interpretation: S Zhang, AKO Wong; (VI) Manuscript writing: All authors; (VII) Final approval of manuscript: All authors.

## Acknowledgments

Part of this work was previously presented at the 2026 International Workshop on Osteoarthritis Imaging (IWOAI).

## Footnote

### Data Sharing Statement

The data that support the findings of this study are openly available in Zenodo at https://doi.org/10.5281/zenodo.18853791, reference number 18853791.

### Funding

This work was supported by Arthritis Society Canada (Ken Smith Stars Career Development Award 21-0035 to AKO Wong) and the Canadian Institutes of Health Research (PJT-166012 to AKO Wong).

### Ethical Statement

The authors are accountable for all aspects of the work in ensuring that questions related to the accuracy or integrity of any part of the work are appropriately investigated and resolved. The study was conducted in accordance with the Declaration of Helsinki and its subsequent amendments. Ethical review was deemed exempt by the University of Toronto Research Ethics Board in accordance with Tri-Council Policy Statement 2.

## Abbreviations

ASD: average surface distance;
CT: computed tomography;
DSC: Dice similarity coefficient;
HD: Hausdorff distance;
HU: Hounsfield Units;
MR: magnetic resonance

