## Supplementary figures and images for "An Automated Algorithm for Improving the Accuracy of CT-Based Deep Learning Acetabular Segmentations Generated by TotalSegmentator v2"

### Figure S1

**Figure S1.** Distributions of slice-wise voxel count differences in the development dataset.

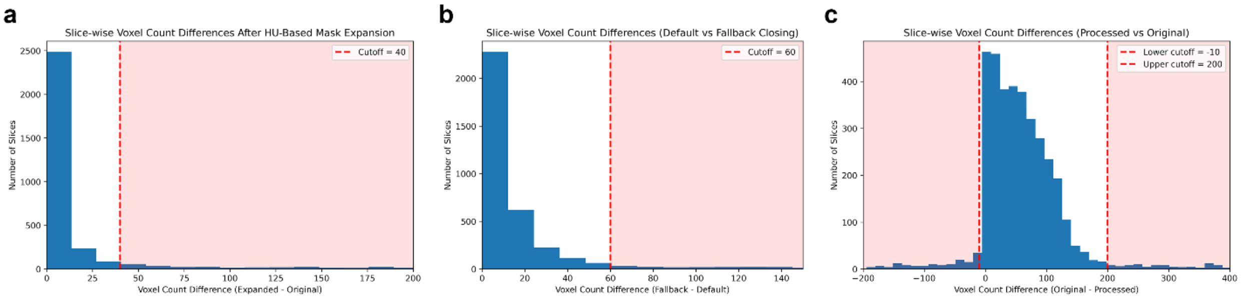
